# Shigellosis caused by *Shigella flexneri* differs by phylogroup and is associated with pINV instability

**DOI:** 10.64898/2026.12.17.26370741

**Authors:** Charlotte E. Chong, Rebecca Ji Bengtsson, P. Malaka De Silva, Xin Xiong, Sharon M. Tennant, Karen L. Kotloff, GEMS Consortium, Danielle J. Ingle, Jane Hawkey, Kate S. Baker

## Abstract

*Shigella* spp. are the leading bacterial cause of moderate-to-severe childhood diarrhoea in lower- and middle- income countries (LMICs) and a WHO antimicrobial resistance (AMR) priority organism, owing to increasing resistance and the lack of widely available licenced vaccine. Understanding pathogen-specific factors responsible influencing disease is critical to inform future treatment and management strategies but, the genetic determinants that contribute to disease manifestation are incompletely understood.

To identify key genetic determinants of clinical disease we performed bacterial Genome Wide Association Studies (bGWAS) on 629 *Shigella flexneri* isolates from South Asia and sub-Saharan Africa coupled with case-control and clinical severity data. We find that specific *S. flexneri* genotypes are associated with disease and clinical severity and further identified 339 genetic variants associated with disease status. These were enriched (9-fold) on the virulence plasmid and experimental data indicates that virulence plasmid instability in Phylogroup 1 (comprised of 66.7% serotype 1b) drives its enrichment among asymptomatic individuals. This, and other credible genetic variants identified, represent candidates for disease biomarkers and/or targets for novel therapeutics.

## Introduction

*Shigella* spp. are a leading cause of diarrhoeal disease globally, with a disproportionate impact in low-and-middle-income countries (LMICs) ^1,2^. Shigellosis causes approximately 212,000 deaths each year; accounting for 12-14% of all diarrhoeal deaths globally and significantly impacting child growth and development ^2–10^. Shigellosis is primarily managed through supportive care and antimicrobial therapy, though there is now widespread multi-drug resistance (MDR) ^3,11–15^. Specifically, 45% of strains in a 2022–2024 surveillance study harboured resistance to three or more antibiotics ^16^, and extensively drug-resistant strains are now emerging ^17,18^.

The genus of *Shigella* is comprised of four distinct species-*S. flexneri*, *S. sonnei*, *S. boydii* and *S. dysenteriae*; with *S. flexneri* causing most (65.9%) paediatric shigellosis in LMICs as measured by the Global Enteric Multicentre Study (GEMS), conducted between 2007 and 2011 ^3,13,14,19,20^. *S. flexneri* remained the predominant (56.2%) species in the more recent (2022–2024) Enterics for Global Health (EFGH) study ^16^, highlighting the importance of *S. flexneri* as a major cause of diarrhoea.

GEMS was a multi-country case-control study that enrolled children seeking care for moderate-to-severe diarrhoea (MSD) and also collected information on clinical outcomes ^21^. Specifically, *Shigella* infection caused up to 67.6% of attributable MSD in some sites and was isolated in up to 78.4 % of dysenteric cases ^21^. Furthermore, a modified Vesikari score; a composite measure of gastroenteritis severity based on symptoms such as diarrhoea, vomiting, fever and dehydration; was also used to quantify disease severity ^21,22^. And, although shigellosis was associated with clinical severity, GEMS also revealed the presence of *Shigella* among control participants (n=860 *S*. *flexneri* isolates, 745 from case patients and 115 from control patients) challenging its dogmatic position as an obligate pathogen ^19^. Although it is known that *S. flexneri* shigellosis may cause more severe disease than some other species ^23,24^ little has been done to agnostically explore pathogen factors that contribute to differences in severity of *S. flexneri* shigellosis.

What is known is that *Shigella* is dependent on a combination of chromosomal and plasmid-encoded virulence factors that enable invasion, intracellular survival and cell-to-cell spread within the colonic epithelium ^25^. Distinct genomic elements known to contribute to infection include unstable transferable pathogenicity islands (PAI) which encode functions such as adhesin production, iron acquisition, stress resistance, metabolic adaptation, and enterotoxin secretion ^26^. Examples include: SHI-1, which carries enterotoxin genes *set1AB* ^27^ and *sigA* ^28^ and the intestinal colonisation gene *pic* ^29^. The distribution of PAIs varies among *S. flexneri* lineage, suggesting that genetic variation may shape disease outcomes ^25,30^.

Another canonical feature of *Shigella* pathogenesis is the invasion plasmid (pINV), which enables cell invasion driving the development of shigellosis ^31–33^. This ∼200 kb plasmid encodes a Type III secretion system (T3SS) and suite of effector proteins that facilitate cellular invasion, intracellular survival, and cell-to-cell spread ^34,35^. Effectors are injected into host cells through the T3SS needle and target signalling pathways in inflammation, immune response, vesicular trafficking, and cytoskeletal rearrangement ^36–38^. Invasion plasmid antigen genes (e.g. *ipaB*, *ipaC* and *ipaD*) are essential for entry into epithelial cells ^39–41^ and additional effectors (e.g. Osp, Ipg, IcsA families) act intracellularly, modulating host function and facilitating replication and spread ^42–45^ ^46^. Hence, while these mechanisms cause widespread cellular damage causing shigellosis symptoms, including dysentery, the loss of pINV results in an avirulent phenotype ^47^.

Owing to the evidence that *S. flexneri* genetic variation may contribute to disease manifestation, here we combined pathogen genomic analysis with clinical metadata from the GEMS study to determine pathogen determinants associated with disease. Using 629 isolates from the GEMS study ^3^, and a broader public dataset of 1,999 isolates, we employ bacterial Genome Wide Association Study (bGWAS), detailed downstream investigations to identify genetic variants associated with disease, including both known and novel factors. The specific finding of instability of the *S. flexneri* Serotype 1b (Phylogroup 1) pINV driving an association with subclinical infection was also externally validated using public data and experimental approaches and thus represents a fundamental advance in our understanding of genetic factors that contribute to clinical outcomes in shigellosis.

## Materials & methods

### Genomic dataset

*S. flexneri* genomes analysed in this study were previously described ^1,3,19,20^ but briefly, comprise 629 *S. flexneri* genomes from the GEMS study (Supplementary Table 1). Of 806 available *S. flexneri* isolates, those lacking case/control designation (n=8) and Serotype 6 isolates (n=147), owing to marked phylogenetic distance ^13^ were excluded. *S. flexneri* isolates and associated case/control metadata analysed in this study were obtained from the GEMS isolate repository, supported by the Gates Foundation. In GEMS, a case was defined as a child with diarrhoea (three or more loose stools within the previous 24h) seeking care a health facility and meeting at least one of the following criteria for MSD: sunken eyes, loss of skin turgor, intravenous rehydration administered or prescribed, dysentery (visible blood in stool), or hospitalisation^1^. Controls were age-, sex-, and geographically-matched children. Disease severity among cases was additionally assessed using the modified Vesikari score (MVS), which incorporates clinical measures including diarrhoea and vomiting duration and frequency, fever, dehydration and treatment requirements^21,22^. Corresponding de-identified and anonymised clinical and epidemiological data are publicly available through the ClinEpiDB platform (Gates Enterics Project, Myron M. Levine, Karen Kotloff, et al. Dataset: GEMS1 Case Control. ClinEpiDB. 03 March 2022, Release 21 (https://clinepidb.org/ce/app/workspace/analyses/DS_841a9f5259/new)).

### Sequence mapping and variant calling

Sequence reads were downloaded from the European Nucleotide Archive (Supplementary Table 1) and adaptors and low-quality bases (Phred score <3) were trimmed with Trimmomatic v0.39^48^ (ILLUMINACLIP:2:30:10, LEADING:3, TRAILING:3), and read qualities were assessed using FastQC v0.11.6 (https://www.bioinformatics.babraham.ac.uk/projects/fastqc/) and multiQC v1.8^49^. Quality control thresholds and sample inclusion criteria were applied as previously described by Bengtsson et al. (2022). QC-filtered reads were then mapped against the Sf2a strain 301 *S. flexneri* reference genome (accession: GCF_000006925.2) with BWA-mem v0.7.12 ^50^. Mapped reads were further filtered (samtools view) and sorted (samtools sort) using the SAMtools suite v1.9 ^51^ and optical duplicate reads were marked using Picard v2.27.1 (https://github.com/broadinstitute/picard). QualiMap v2.2.2 ^52^ was used to evaluate mapping qualities and estimate mean sample depth of coverage. Sequence reads for some GEMS isolates were combined to increase overall sample depth of coverage, as previously described ^3^. Sequence variants were identified against the *S. flexneri* reference genome (accession: GCF_000006925.2) using SAMtools v1.9 mpileup and bcftools v1.9 ^51^. Low-quality single nucleotide polymorphisms (SNPs) were filtered out if mapping quality was <60, variant quality score was <30 and read depth was <4.

### Phylogenetic reconstruction

Filtered SNP variants were used to generate a reference-based pseudogenome for each sample. Regions containing phage and insertion sequences were identified from the reference genome, and masked using BEDTools v2.28.0 maskfasta ^53^. The chromosome only sequences from the masked pseudogenomes were extracted and Gubbins v2.3.4 ^54^ used to remove regions of recombination. This generated a chromosomal SNP alignment length of 34,904 bp. Maximum-likelihood phylogenetic reconstruction was inferred with IQ-TREE v2.0 ^55^ using the GTR model, incorporating FreeRate nucleotide substitution (+R) and ascertainment bias correction for a SNP-only alignment (+ASC), with, 1,000 bootstrap replicates. Visualisations were performed using interactive Tree of Life (iTOL) v7 ^56^.

### Genome assembly and annotation

Draft genome sequences were assembled using Unicycler v0.4.9 ^57^ with -min_fasta_length set at 200 and annotated using Prokka v1.14.0 (database release as of October 2025) ^58^. A *S. flexneri* pangenome was constructed using GFF annotation files as input for Panaroo v1.2.9 (default parameters) ^59^. Protein-coding sequences of the pangenome and GWAS associated clusters of orthologous groups (COGs – see below) were assigned to COG functional categories using eggnog-mapper v.2.1.15 ^60^ using default parameters for bacteria and the search tool DIAMOND v2.0.15 ^61^.

### Genome-Wide Association Study (GWAS) analysis

Genome-wide association analyses were performed to identify genetic variants associated with case/control status. GWAS analyses were carried out using three complementary approaches examining SNPs, unitigs, and genes (i.e. COGs as defined in the pangenome) presence to capture multiple levels of genetic variation.

SNPs identified as described above were extracted and merged VCF files were used as an input for the GWAS analysis. To generate the GWAS unitig input unitig-counter v1.1.0 was used ^62^. For investigation of COGs, the presence/absence matrix from the pangenome was used as an input for GOG-based genome-wide association analysis. All three inputs were tested for association with phenotype (Supplementary Table 1) using Pyseer v1.3.10 ^63^. Three complementary modelling approaches were applied: a fixed effects model (FEM), a linear mixed model (LMM) and an elastic net model. Population structure was controlled using phylogenetic distances derived from a midpoint-rooted phylogeny (described above). Variants identified by all three modelling approaches were considered robust associations and used in downstream analysis. To further characterise SNP variants that were associated with clinical outcomes in the bGWAS, SnpEff v5.1 was used to predict the functional effect ^64^.

### Detection of pINV in *Shigella* isolates

A combination of mapping and pINV-associated COG detection was used to infer pINV presence. Specifically, pangenome analysis of all isolates and pINV from the *S. flexneri* reference genome, Sf2a strain 301 (pCP301, accession: NC_004851.1) was used to identify the presence and count of 272 pINV-associated COGs among isolates. GEMS isolates that contained ≥100 orthologous genes and mapped to pINV from the *S. flexneri* reference genome, Sf2a strain 301 (pCP301, accession: NC_004851.1) with ≥60% coverage were classified as containing the *Shigella* invasion plasmid (Supplementary Table 1). These thresholds were chosen based on frequency distributions of these characteristics within the dataset (Supplementary Figure 1).

To further characterise pINV presence/absence, we mapped a much larger collection of 1,999 *S. flexneri* isolates to the chromosome and plasmid of Sf2a strain 301 (accession: GCF_000006925.2) using RedDog v1.b11 (https://github.com/katholt/reddog-nf). Briefly, RedDog maps reads with Bowtie2 v2.2.9 using the --sensitive-local parameter ^65^. SAMtools v1.1 was used to keep high quality SNP calls (phred score 20, read depth >5, heterozygous calls removed) ^51^. Genomes passed mapping quality control if their read depth across the chromosome was >10x and >50% of reads in the sample mapped to the reference genome. We then compared mapping coverage of isolates across the different *S. flexneri* phylogroups (Supplementary Table 2.) with isolate phylogroups being defined using Flex-It, from where the larger dataset derived ^66^.

### Comparative phylogenetics of genome phylogenies with pINV

Comparative phylogenetics of pINV and the *S. flexneri* chromosome was carried out and visualised with Dendroscope ^67^. Briefly, a phylogeny of the chromosomal mapping of GEMS isolates (as described above) was analysed along-side a pINV-only phylogeny. To generate the pINV phylogeny, GEMS isolates deemed to contain the *Shigella* invasion plasmid (as above) were mapped against the *S. flexneri* reference genome, Sf2a strain 301 pINV (pCP301, accession: NC_004851.1) and the phylogenetic tree was inferred as described above with a SNP alignment length of 1,890 bp. A tanglegram visualisation was performed using Dendroscope ^67^ and is presented in Figure 4A.

### Plasmid stability

A subset of representative (of sequence diversity) matched *S. flexneri* strains from GEMS were used in experiments. These were: four serotype 1b (PG1) and one serotype 2a (PG3), 2b (PG3), 3a (PG2), Y (PG6) and X(E1037) (PG6) (GEMS isolate identifiers: 403048, 603569, 603183, 600702, 102075, 102295, 102759, 300209 & 401674) (Supplementary Table 1). For plasmid stability experiments strains were grown in 2 mL Tryptic Soy Broth (TSB) (Sigma, UK) overnight incubating at 37 °C with 250 rpm. Overnight cultures were diluted in fresh TSB broth at a 1:100 (v/v) and serially diluted using sterile phosphate buffered saline (PBS) (Severn Biotech, UK). 50 μL of the 10^−6^ and 10^−7^ dilutions were then plated onto tryptic soy agar (TSA) (Sigma, UK) plates containing Congo Red dye (Sigma, UK) at 0.1 mgmL^−1^. Plates were incubated at 37 °C for 24 hours, after which the numbers of red and white colonies were recorded for each of the plates manually, supported by a colony counter. As previously described, we used red *Shigella* colonies as a proxy for pINV presence (as virulent *Shigella* bind the dye to form red colonies on agar) and white colonies for pINV-absence (as non-virulent, plasmid-cured strains appear white and larger) ^68,69^. Plasmid stability was assessed during serial passage experiments by quantifying the proportion of plasmid-containing (red) colonies at each passage. Each quantification was repeated in technical triplicates over 19 passages, and the proportion of red colonies were plotted for each of the strains using the R package ggplot2 ^70^. A minimum of 21 colonies were counted for each calculation.

Statistical analysis of colony counts was performed by a generalised linear mixed-effects model with passage number, phylogroup, and their interaction included as fixed effects and isolate included as a random effect. To compare plasmid loss rates between isolates, the proportion of plasmid-containing colonies was log-transformed and linear regressions were fitted against passage number for each isolate. Resulting slope coefficients were compared among phylogroups using one-way ANOVA followed by Tukey’s HSD post-hoc tests. More negative slopes indicated faster plasmid loss.

### In silico characterisation of bGWAS associated variants

RNA secondary structure predictions were performed using RNAfold webserver (accessed October 2026) from the ViennaRNA package ^71^. Minimum free energy (MFE), centroid structures, ensemble free energy, MFE frequency and ensemble diversity were calculated using the ViennaRNA RNAfold web server ^71^. Accessibility of individual nucleotides was assessed using RNApfold, which estimates the probability that nucleotides remain unpaired within the thermodynamic ensemble ^72^. Predicted effects of amino acid substitutions on protein stability were evaluated using DynaMut2, which estimates changes in Gibbs free energy (ΔΔG) between wild-type and mutant proteins ^73^. Potential effects of amino acid substitutions on protein structural and functional properties were further investigated using ESMC and ESMFold2, a protein language model that presents sequence-based representations associated with protein structure and function. Feature profiles were compared between wild-type and mutant proteins to identify mutation-associated changes in regions surrounding the variant site ^74,75^.

### Statistical analyses

The global association between phylogroup, case/control status, and virulence plasmid presence/absence was assessed using a Fisher’s exact test across all phylogroups. Pairwise comparisons were then conducted for each phylogroup (n=5) against all others combined, with odds ratios (ORs) and 95% confidence intervals calculated using Fisher’s exact method. P-values from pairwise comparisons were adjusted for multiple testing using the Benjamini-Hochberg false discovery rate (FDR) procedure. The genomic distribution of significant bGWAS loci was compared between case- and control-associated variants using Fisher’s exact tests, with loci classified according to their genomic location on the chromosome or pINV. To assess whether phylogroups were associated with disease severity, modified-Vesikari scores for case isolates were compared using Kruksal-Wallis test followed by Dunn’s post hoc test for pairwise comparisons. The association between pINV presence/absence and case/control status was assessed using Fisher’s exact test with odds ratios and 95% confidence intervals. This analysis was performed across the whole dataset and repeated in PG1 and non-PG1 isolates. To assess virulence plasmid carriage across a broader collection of *S. flexneri* isolates we used a Kruksall-Wallis rank sum test followed by Dunn’s test with Bonferroni correction for multiple testing. To look at differences in pINV coverage between PG1 and non-PG1 isolates in the global *S. flexneri* dataset we used a Mann Whitney U test.

The proportion of genes assigned to each eggnog COG category was compared between the pangenome (i.e. all COGs) and COGs significantly associated with case or control status in bGWAS. Differences in COG category distributions among these groups were assessed using a Pearson’s chi-squared test. To identify categories contributing to observed differences, individual COG categories were compared using Fisher’s exact tests, with Benjamin-Hochberg correction for multiple testing. Differences in the number of GWAS-associated SNPs between PG1 isolates and all non-PG1 isolates were assessed using an unpaired two-sample Student’s *t*-test. The relationship between virulence plasmid coverage and the number of GWAS-associated SNPs in PG1 isolates was evaluated using linear regression, assessed using the coefficient of determination (*R*^2^). Associations between phylogroup and bGWAS-recovered pINV encoded SNPs were assessed using Fisher’s exact test. P-values were adjusted using the Benjamin-Hochberg false discovery rate correction. All statistical analyses were performed using R v4.4.

## Results

### The severity of S. flexneri differs by phylogroup

To explore broad associations of *S. flexneri* genetic background with disease, we determined the associations of Phylogroup assignment, determined using FlexIt ^66^) with case/control status and severity scores. In total, 629 isolates from 12 serotypes (1a, 1b, 2a, 2b, 3a, 3b, 4a, 5b, 7a, X, X(E1037) and Y) spanned five phylogroups (PG1, PG3, PG2, PG6 and PG7) (Figure 1A, (Supplementary Table 1), with Serotype 2a (35.6 %, 224/629) and Phylogroup 3 (PG3, 57.1 %, 359/629) representing the highest proportions (Figure 1B) ^19^. Additional geographical data revealed that PG1, PG2 and PG3 were present across all study countries, PG6 was restricted to West Africa and Bangladesh, and PG7 isolates derived from India and Bangladesh (Figure 1C).

**Figure 1.**
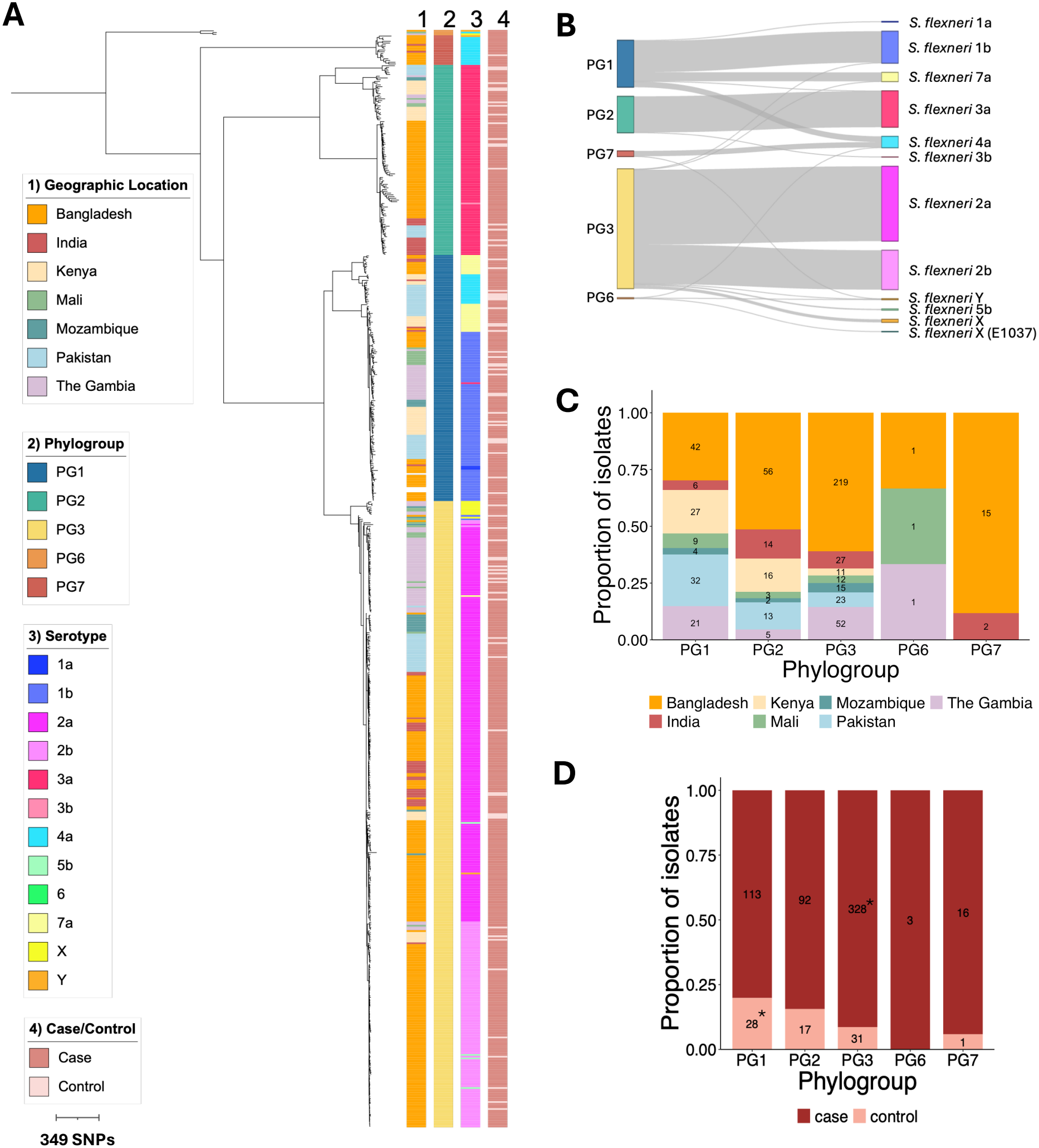
Population structure of *S. flexneri* genomic subtypes across GEMS study sites. **(A)** A midpoint rooted maximum likelihood phylogenetic tree constructed using 349 SNPs from alignments of 629 *S. flexneri* genomes from GEMS. Metadata tracks show geographic location, phylogroup, serotype and case/control designation coloured according to the inlaid keys. **(B)** Sankey diagram shows correspondence between phylogroup and serotype within the *S. flexneri* population, with PG1 associated mainly with serotypes 1a and 1b, PG2 with serotype 3a, and PG3 with serotypes 2a and 2b. In contrast, PG6 and PG7 contributed relatively few isolates and were distributed among several minor serotypes. **(C)** Stacked bar plot showing the proportion of isolates from each geographic location included in the GEMS study within each *S. flexneri* phylogroup (PG1, PG2, PG3, PG6, and PG7). Numbers within each bar indicate the corresponding number of isolates. **(D)** Stacked bar plot showing the proportion of case (dark red) and control (light pink) isolates within each *S. flexneri* phylogroup (PG1, PG2, PG3, PG6, and PG7). Numbers within each bar indicate the corresponding number of isolates and asterisks mark significant differences in case/control participants in PG1 and PG3 (Fisher’s exact p< 0.05).

Correlation with clinical data further revealed that Phylogroup distribution differed between case and control isolates (Fisher’s exact, p = 0.007) (Figure 1D). Iterative association of individual Phylogroups with case status showed PG3 was significantly enriched among cases (OR 2.17, 95% CI 1.30-3.66, FDR-adjusted p = 0.008) relative to other phylogroups, while PG1 was significantly underrepresented and was correspondingly enriched for controls (OR 0.45, 95% CI 0.26-0.78, FDR-adjusted p = 0.008, Figure 1D). No significant associations with either case or control status were observed for PG2, PG6 or PG7 (Figure 1D). Thus, PG1 was associated with control status, while PG3 was associated with case status (Figure 1D). Unsurprisingly then, in a head-to-head comparison, PG3 isolates were significantly more likely (OR 2.62, 95% CI 1.51 – 4.56, p= 0.001) to be from case status participants than PG1 isolates (Figure 1D). Notably, modified-Vesikari scores (available for 373 of 629 isolates, Supplementary Table 1) did not differ significantly among phylogroups (Kruksal-Wallis, p = 0.43) including an explicit comparison between PG1 and PG3 (Supplementary Figure 2). Thus, although phylogroup was associated with MSD case status, no corresponding differences were detected using the MVS.

### bGWAS shows strong association of pINV with disease

To identify genetic variants associated with disease, we performed bGWAS using participant case/control status as the phenotype. This identified various significantly associated genetic determinants (i.e. ‘hits’), including SNPs (n= 162 case-associated, n = 4 control-associated, with likelihood ratio test (lrt) p < 0.01), COGs (i.e. genes, n= 126 case-associated, n=45 control-associated, with lrt p < 0.05) and unitigs (n= 2 control-associated, with lrt p < 6.86E-07, Supplementary Table 3, 4 & 5). Genome location categorisation of bGWAS SNP hits revealed an enrichment on the virulence plasmid (pINV) relative to the chromosome with, 41.6% (n=69/166) of hits mapped to pINV despite the plasmid comprising only 4.6% of the total genome length (i.e. representing a 9-fold enrichment on pINV, Figure 2A). A similar pattern was observed for COGs, with 55.5% (n=95/166) on pINV compared with 30.4% (n=52/171) on the chromosome, while one significant unitig hit was found on each of the chromosome and pINV. Hence, pINV variants are key, but not sole, determinants of disease in *S. flexneri* (Figure 2A).

**Figure 2.**
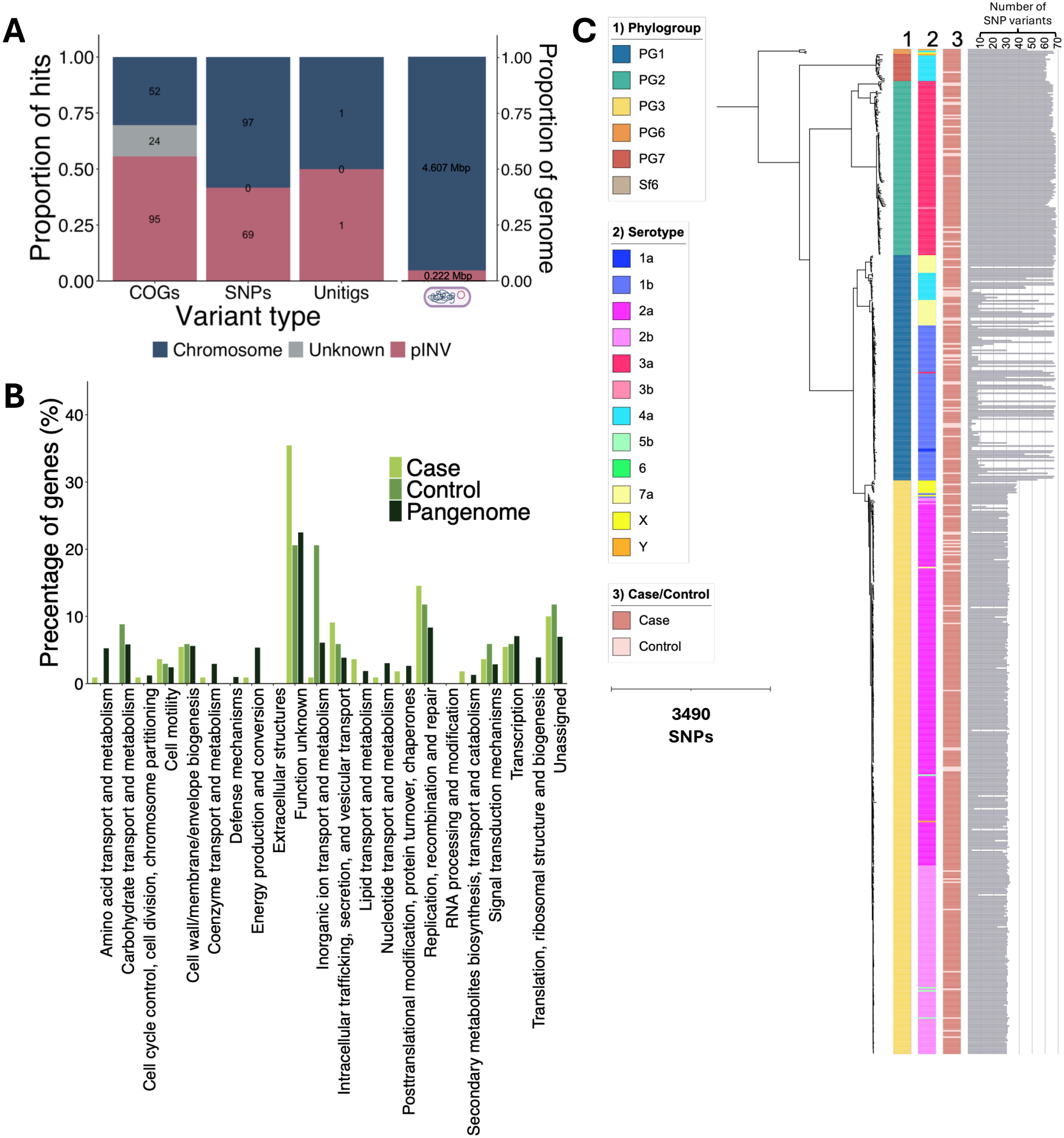
Genome-wide association study identifies plasmid-associated variants association with disease status in *S. flexneri*. **(A)** Summary of significant GWAS hit distribution across variant type and genome location. The left-hand stacked bar plot shows the proportion of variants (SNPs, COGs, unitigs, with counts overlaid) found on the chromosome or pINV. The right-hand bar shows the relative size of the chromosome and pINV to highlight the enrichment of associations on pINV. **(B)** Functional annotation of the pangenome and bGWAS associated COGs. Bar plot showing the distribution of COG functional categories among pangenome genes (n= 5734), case-associated bGWAS loci (n= 110) and control-associated bGWAS loci (n = 34). Bars represent the percentage of genes assigned to each functional category based on COG annotation. Dark green bars represent all genes in the pangenome, light green bars indicate case-associated loci, and medium green bars indicate control-associated loci identified by bGWAS. Genes for which no COG functional category could be assigned are classified as “Unassigned”. **(C)** Maximum-likelihood phylogenetic tree of *S. flexneri* isolates annotated with phylogroup, serotype, case/control status, and a bar chart showing the number of SNP variants associated with case status for each isolate. Phylogroup distinct patterns are observed where PG1 isolates more frequently contain lower numbers of SNP variants.

Evidencing the utility of this approach, many case-associated variants were located in genes with established roles in pathogenesis (Supplementary Table 3, 4, & 5). These included the virulence regulator *virK* and several Type III secretion system (T3SS)-associated genes, invasion plasmid antigen *ipaD,* and effector proteins *ospC* and *ipgB* ^76^. Hits to the chromosome however were in genes involved in metabolism, respiration, transcription and stress adaptation including *caiA* (involved in L-carnitine metabolism), and *ccmC,* a membrane component of cytochrome *c* maturation ^77,78^. Further hits were identified in *metH* and *metG* involved in methionine biosynthesis, with the potential to contribute to antimicrobial responses ^79,80^. Collectively, this suggests that, alongside classic virulence determinants, variation in core physiological processes may contribute to differences in clinical outcomes (Supplementary Table 3, 4 & 5).

To determine whether certain functional groups were over-represented, we assessed the enrichment of COG hits across functional categories in the pangenome. The overall distribution of COGs differed significantly among case- and control-associated hits, and the total pangenome (χ^2^= 78.3, df = 42, p = 5.7×10^−4^, Figure 2B). The COG categories enriched among case-associated hits included ‘Function Unknown’, ‘Intracellular trafficking, secretion and vesicular transport’ and ‘Replication, recombination and repair’. Notably, modified intracellular trafficking and secretion functions is consistent with their known involvement in pathogenesis ^81^ while enrichment of Function unknown COGS might indicate the existence of uncharacterised virulence factors (Figure 2B).

### Phylogroup 1 S. flexneri frequently lack pINV

As most case-associated hits were found on pINV, we characterised their distribution across the *S. flexneri* population structure (Figure 2C). This revealed that case-associated pINV SNPs were reduced in PG1, possibly indicating reduced pINV presence. Since PG1 was also associated with control status we then sought to disentangle the relationship among PG, case-control status, and pINV presence.

To resolve the intersection between pINV, PG, and cases-control status, we determined pINV presence across all isolates (Methods, Supplementary Figure 1). This revealed that pINV was widespread (present in 83% (n=521/629) of isolates) among *S. flexneri*, with presence varying across Phylogroup (Figure 3A). Specifically, while only 39.0% (n=55/141) of PG1 isolates contained pINV, pINV was present in 95.5% (n=466/488) of isolates belonging the other Phylogroups. Across the whole dataset, pINV presence was associated with case status (OR 2.52 95% CI 1.48 – 4.3, p=0.001) (Table 1), and pINV presence was also significantly associated with PG (Fisher’s exact, p < 0.0001, Supplementary Table 1). To explore possible confounding (of the association between pINV presence and case status by Phylogroup), we stratified the association of pINV-presence with case status by Phylogroup (specifically PG1 vs. other and all PGs) which showed that the association of pINV presence and case status existed within PG1 but not among other PGs (Table 1). Hence, the relationship between case status and pINV presence is driven by phenomena in PG1. Notably however, although PG1 was much less likely to contain pINV than other phylogroups (OR 33.12 95%CI 19.20 – 57.14, p<0.0001, Figure 3A), the proportion of PG1 isolates containing pINV was also reduced in case status isolates (Figure 3A), indicating a general instability in the pINV in PG1 responsible for the reduced disease occurrence.

**Figure 3.**
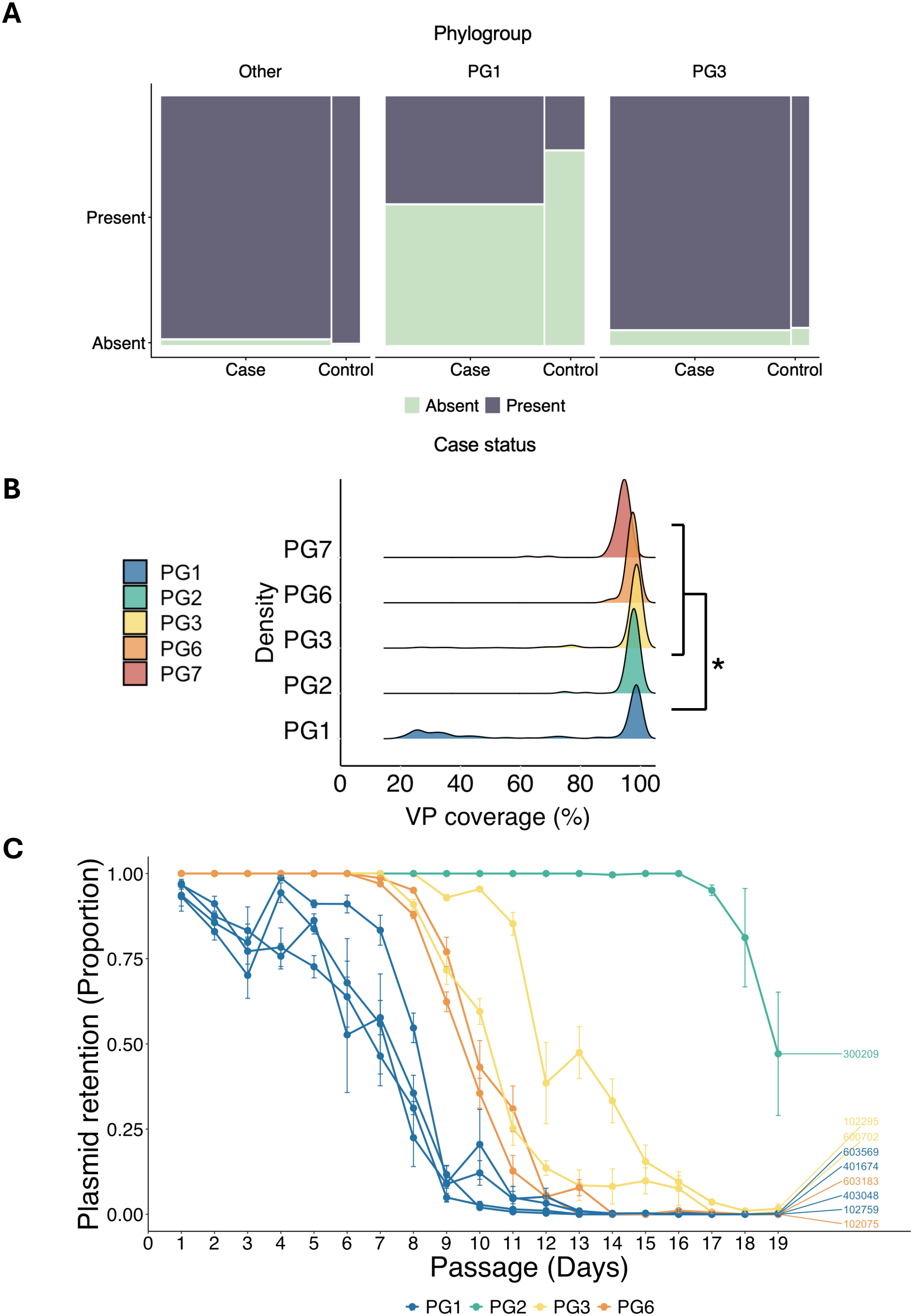
Virulence plasmid retention across *S. flexneri* phylogroups. **(A)** Distribution of pINV presence and case and control status across isolates in different phylogroups. The size of the boxes are proportionate to the number of isolates in which pINV is present (grey) or absent (green) for each status group, with case leftmost and control rightmost for each phylogroup (labels above). **(B)** Ridge density plots showing the distribution of VP coverage (%) among isolates belonging to phylogroups PG1, PG2, PG3, PG6 and PG7. The x-axis represents the percentage of the virulence plasmid reference sequence covered by sequencing reads, while the y-axis indicates the density of isolates as each coverage value. Most isolates exhibited high VP coverage (>90%), consistent with widespread carriage across the population, while PG1 displayed a broader distribution with a distinct secondary peak at lower VP coverage values. The density plots are scaled independently to visualise the coverage distribution within each phylogroup. **(C)** Plasmid retention was tracked over 19 serial passages, each coloured line represents an individual isolate, grouped according to phylogroup (PG1, PG2, PG3 and PG6). Labels at the right of each line denote isolate IDs. Points represent the mean plasmid retention at each passage, and error bars indicate the standard deviation of biological replicates. PG1 isolates exhibited rapid plasmid loss, reaching complete loss by passage 13. In contrast PG2, 3 and 6 displayed more delayed plasmid loss. Mean slopes (log-transformed plasmid retention per passage) were −0.95 for PG1, −0.92 for PG6, −0.44 for PG3 and −0.02 for PG2.

**Table 1.** Odds ratio (OR) of case status based on pINV presence across isolate sets.

| **Isolate set** | ***N*** | **OR** | **95% CI** | **p-value** |
|---|---|---|---|---|
| **All** | 629 | 2.52 | 1.48 – 4.3 | P=0.001 |
| **PG1 only** | 141 | 2.81 | 1.05 – 7.5 | P=0.038 |
| **All non PG1** | 488 | 0.89 | 0.20 – 3.93 | P=0.880 |

To externally validate this observation outside of the GEMS study, we extended our analysis to a public collection of 1,999 *S. flexneri* isolates (Supplementary Table 2)^66^. Mapping coverage of sequencing reads against pINV confirmed reduced coverage of pINV in PG1 relative to other phylogroups (Figure 3B, Supplementary Table 2). This pINV mapping coverage differed significantly (Kruksal-Wallis, p< 2.2×10^−16^) among the five phylogroups with PG2 (mean mapping coverage = 97.1%), PG6 (97.1%), PG3 (95.2%), and PG7 (93.5%) showing consistently high coverage, indicating widespread pINV retention. Contrastingly, PG1 had reduced coverage (76.3%), with substantially greater variation suggesting that reduced pINV presence in PG1 is a recurrent feature across globally assembled *S. flexneri* rather than a GEMS-specific finding (Figure 3B). It is also notable that most isolates of *S. flexneri* from publicly available data are derived from clinical surveillance i.e. from cases ^66^, again pointing toward a generalisable instability of pINV in PG1.

### PG1 pINV is unstable relative to other PG pINVs

To confirm that the *in silico* finding of reduced pINV in PG1 reflected relative plasmid stability, we determined the rate of pINV loss through daily passage among isolates from four phylogroups (PG1, PG2, PG3 & PG6). We found that the rate of pINV loss differed, with PG1 isolates exhibiting earlier, more rapid loss relative to other PGs and almost complete by Day 9 (Figure 3C). Among the other PGs: PG6 showed an intermediate phenotype with loss by Day 12; PG3 better retained pINV though with greater variability among isolates and complete pINV loss occurring by Day 14; and PG2 exhibited stable pINV, with the isolate showing only partial loss over the final Days 16 – 19. Differences in the rate of pINV loss among PGs were statistically significant (one-way ANOVA on per-isolate slopes, F= 19.85, p= 0.003), with post-hoc Tukey testing confirming that PG1 lost the plasmid significantly faster than both PG2 (p= 0.005) and PG3 (p= 0.019) (and PG2 and PG6 also differing significantly, p=0.008). Quantitatively, the mean rate of pINV loss in PG1 was approximately 2.2-fold greater than in PG3 (mean slopes = −0.95 and −0.44 respectively). To confirm that the laboratory representatives represented lineage-specific pINV, we determined the evolutionary relationships between pINV and PG by comparing chromosomal and pINV phylogenies. This revealed a monophyletic (within PG) concordance of chromosome and pINV, indicating a lack of recent horizontal transfer of pINV among *S. flexneri* PGs (Figure 4B). These findings suggest that pINV is a generalisable lineage-specific trait, with the case-associated PG3 pINV (roughly corresponding to *S. flexneri* 2a/b) being relatively stable and control-associated PG1 pINV being more prone to plasmid loss.

**Figure 4.**
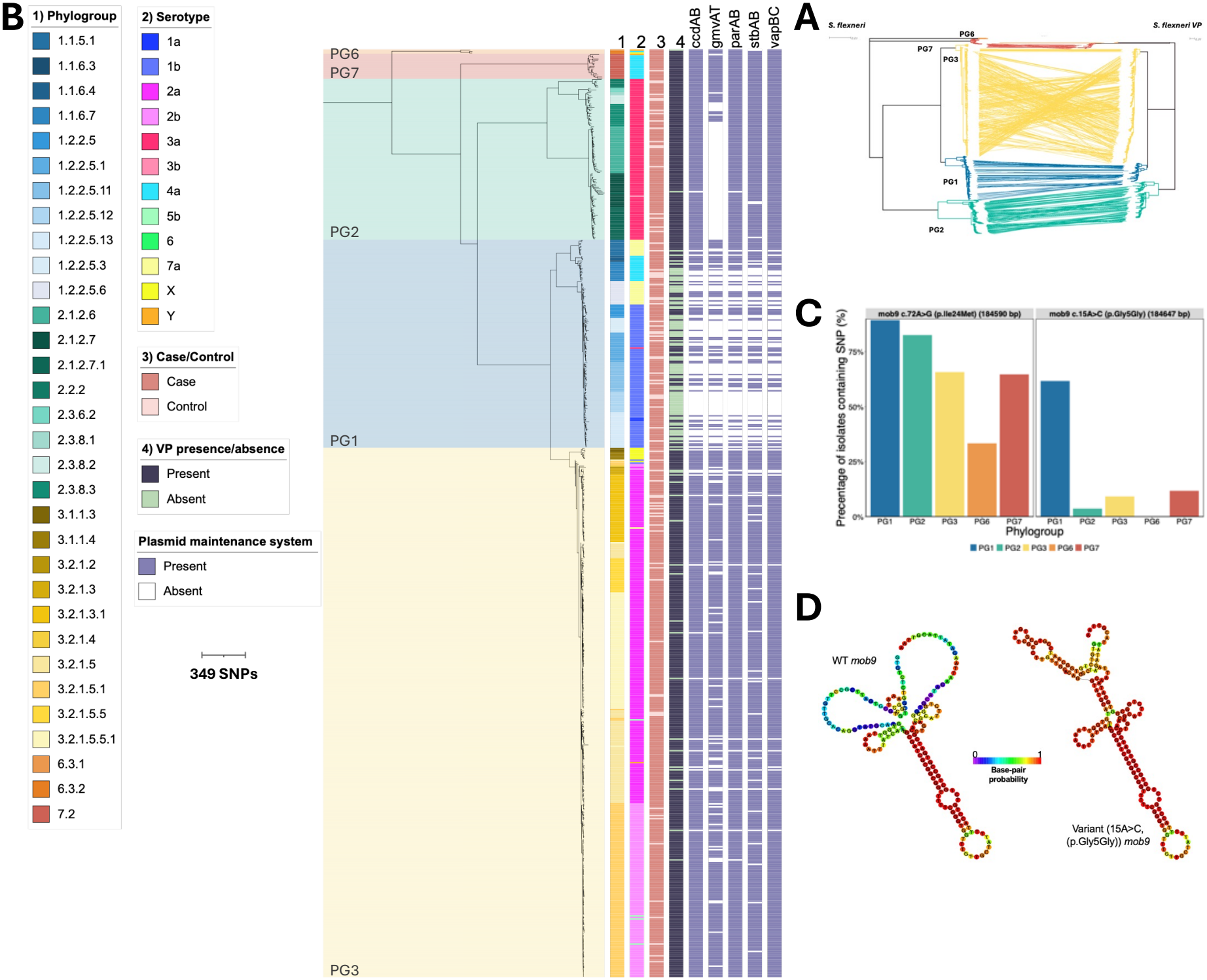
The phylogenetic correlations of pINV, including potential drivers of instability. **(A)** The *S. flexneri* virulence plasmid does not horizontally transfer between isolates of different phylogroups. The whole-genome phylogeny of *S. flexneri* constructed using core genome SNPs from alignments is shown on the left, with phylogroups (PG1, PG2, PG3, PG6 and PG7) highlighted in colour. The plasmid tree, on the right, is constructed from isolates containing the virulence plasmid. Individual isolate genome pairs are joined to their plasmid phylogenetic position by intervening coloured lines. No instances of horizontal transmission of the virulence plasmid between phylogroups were observed, with the virulence plasmid phylogeny remaining largely concordant with the chromosomal phylogeny. **(B)** A midpoint rooted maximum likelihood phylogenetic tree of 629 *S. flexneri* genomes from GEMS with subsequent metadata tracks showing phylogroup, serotype, case/control status, presence of absence of the virulence plasmid and plasmid maintenance systems coloured according to the inlaid keys. The distribution of maintenance systems is shown in context of population structure, highlights that their presence is not restricted to specific phylogroups. **(C)** Bar plot shows the percentage of isolates within each phylogroup (PG1, PG2, PG3, PG6 and PG7) containing SNPs in the *mob9* gene at genome positions 184590 bp and 184647 bp in the reference genome. These variants correspond to a synonymous substitution, 15A>C (p.Gly5Gly), and a non-synonymous substitution, c.72A>G (p.Ile24Met). Both SNPs are significantly associated with PG1 (*p <*0.05) Fisher’s exact test, with *P* values adjusted for multiple testing using Benjamin-Hochberg false discovery rate (FDR) correction). Colours indicate phylogroup. **(D)** Predicted centroid structures of wild-type (WT) and variant (15A>C, p.Gly5Gly) *mob9* transcripts, including 50 bp upstream of the coding sequence. Nucleotides are coloured according to base-pair probability (0-1), with higher values indicating greater confidence in predicted structure.

Having determined that PG1 pINV was less stable, we sought to uncover the mechanism. First, we examined known pINV plasmid maintenance systems (specifically, *ccdAB*, *gmvAT*, *parAB*, *stbAB* and *vapBC*) ^82–85^ and found that isolates with pINV generally retained all plasmid maintenance systems (and isolates without pINV lacked these systems, Figure 4B, Table 2). The notable exception was the relative absence of *gmvAT (*a system promoting maintenance of pINV in *S. flexneri,* but not *S. sonnei*, at a lower, environmental temperature ^83^, in most (80.7 %, 88/109) PG2 isolates (∼Serotype 3a, Figure 4B). Hence, despite the high absence of pINV in PG1, known plasmid maintenance systems were generally conserved in pINV in this phylogroup (Figure 4B, Table 2).

**Table 2.** Presence of plasmid maintenance systems across phylogroups and pINV presence.

| **Isolate set** | ***N*** | **Maintenance system presence (%)** |  |  |  |  |
|  |  | ***ccdAB*** | ***gmvAT*** | ***parAB*** | ***stbAB*** | ***vapBC*** |
|---|---|---|---|---|---|---|
| **All** | 629 | 85.1 | 64.4 | 85.2 | 82.0 | 84.9 |
| **VP present** | 521 | 100 | 76.0 | 100 | 96.4 | 99.8 |
| **VP absent** | 108 | 13.0 | 8.3 | 13.9 | 13.0 | 13.0 |
| **PG1 VP +** | 55 | 100 | 80.0 | 100 | 98.2 | 98.2 |
| **PG1 VP -** | 86 | 8.1 | 5.81 | 7.0 | 9.3 | 5.81 |
| **PG2 VP +** | 108 | 100 | 19.4 | 100 | 97.2 | 100 |
| **PG2 VP -** | 1 | 0 | 0 | 0 | 100 | 100 |
| **PG3 VP +** | 339 | 100 | 90.9 | 100 | 95.6 | 100 |
| **PG3 VP -** | 20 | 30.0 | 15.0 | 40.0 | 25.0 | 35.0 |
| **PG6 VP +** | 2 | 100 | 100 | 100 | 100 | 100 |
| **PG6 VP -** | 1 | 100 | 100 | 100 | 0 | 100 |
| **PG7 VP +** | 17 | 100 | 94.1 | 100 | 100 | 100 |
| **PG7 VP -** | 0 | 0 | 0 | 0 | 0 | 0 |

To explore alternative mechanisms of PG1 pINV instability, we investigated bGWAS-associated SNPs on pINV. Of the 69 pINV-affected genes, only two SNPs, both in *mob9* (locus ID: CP0228) at genomic positions 184590 bp and 184647 bp were significantly associated with PG1 (Fisher’s exact test FDR = 1.64 x 10^−8^ and 2.16 x 10^−37^ respectively), both of which were also associated with control status (Figure 4C). The SNPs encoded a synonymous substitution, 15A>C (p.Gly5Gly), in codon 5, and a non-synonymous substitution, c.72A>G (p.Ile24Met), in codon 24 respectively. Predicted protein structural modelling suggested that the non-synonymous substitution had only a modest destabilising effect on the predicted protein structure (ΔΔG = −0.69 kcal/mol) so we further explored the impact on secondary RNA structure.

RNA secondary structural modelling indicated that the PG1-enriched synonymous 15A>C substitution stabilised the coding RNA to a more favourable fold (MFE −64.5 vs −59.1 kcal/mol) (Figure 4D). Crucially, when the upstream translation-initiation region was included, this coding sequence conformation increased single-strand accessibility of both the putative Shine-Dalgarno sequence (unpaired probability 0.54 vs 0.49) and the GTG start codon (0.40 vs 0.16), likely boosting translation initiation of *mob9* in PG1. Although there is poor functional characterisation of *mob9*, it is annotated as a plasmid mobilisation protein and is conserved across both the *Shigella* pCP301 virulence plasmid and *Escherichia coli* ColE1-family plasmids. And, while the short length of the mob9 protein (59aa) suggests it is unlikely a catalytic relaxase it may function as an accessory peptide (e.g. like MobC) with nickase/regulatory activity of which increased expression would be consistent with pINV instability in PG1.

## Discussion

Here, we investigated the genetic determinants of disease outcome in S. flexneri and identified phylogroup-level associations with case/control status, candidate genetic variants of disease association, and uncovered differential PG pINV stability.

The finding that PG3 was significantly enriched among cases is consistent with previous work. PG3 corresponds to *S. flexneri* serotype 2a which was the most globally dominant *S. flexneri* serotype, across both GEMS and EFGH studies ^13,86^. It is likely that the accumulation and maintenance of key virulence factors, pathogenicity islands such as SHI-1 and chromosomally encoded antimicrobial resistance determinants (such as the Shigella Resistance Locus), and O-antigen characteristics contribute to this enhanced virulence and international dominance of serotype 2a ^3,13,87,88^. Although phylogroup was associated case status, no significant differences in MVS were observed. However, as this metric was developed primarily for assessing gastroenteritis caused by other pathogens, it may not capture the severity of invasive *Shigella* infections. Therefore, the absence of an association does not exclude differences in disease severity between phylogroups.

In contrast, PG1 was significantly enriched among control isolates and had an unstable pINV. Understanding the clinical and epidemiological implications of this finding is an important area of future research. From an individual patient perspective, control isolates in GEMS were derived from case-matched individuals who had been diarrhoea free for seven days ^1^. Hence, it is unclear whether controls are individuals in whom avirulent (i.e. pINV negative) PG1 *S. flexneri* is asymptomatically circulating or represent convalescent carriage of a recent virulent (i.e. pINV positive) PG1 infection that lost an unstable pINV *in situ*. Longitudinal sampling of individual *S. flexneri* infections is required to differentiate these possibilities. From an epidemiological perspective, PG1 has caused a historically small proportion of shigellosis in LMIC settings though some associated serotypes of 4a and 1b have recently expanded in LMIC settings (2022-2024 in EFGH ^16^ and in England respectively (between 2019-2024) ^89,90^. Given that a- or pauci-symptomatic circulation can contribute substantially to overall pathogen circulation ^91,92^. Further investigation of the link between pINV loss and PG1 infection severity and course are likely to be key in understanding persistence of shigellosis.

We would also anticipate a *Shigella* subtype associated with asymptomatic circulation to have a unique ecological signature, and there are certain features of PG1 that support this. In lineage defining work, PG1 was found to be the oldest *S. flexneri* lineage, having arisen between 1341 and 1659, nearly more than two centuries earlier than PG3 and PG5 which emerged between 1822 and 1848 ^13,66,93,94^. This prolonged circulation is also consistent with the large number of serotypes (n=5, Figure 1B) contained within PG1 suggesting that PG1 continues to diversify through serotype switching ^3^. PG1 is also the only *Shigella* subtype to have been convincingly (i.e. appropriate sampling and genomically confirmed) found circulating in non-human primates including yaks, dairy cows and beef cattle in China ^93^. Hence, it may be that the ancestral PG1 lineage is supported by alternative environmental and zoonotic transmission routes, reducing the importance of pINV.

Typically, pINV is stabilised by multiple plasmid maintenance systems, including toxin-antitoxin and partitioning systems, that act cooperatively to promote inheritance ^34,82,84,95^. Our results do not contradict this with isolates with pINV in our dataset typically retaining the multiple maintenance loci. Although not further investigated, we did find however, that this relationship was not absolute with PG2 serotype 3a isolates typically lacking gmvAT and retaining the VP. This locus is not universally required for plasmid maintenance, and its absence in *S. sonnei* means pINV is maintained only at 37°C, and not 30°C ^83^. Notably, serotype 3a has recently undergone international dissemination as a sexually transmissible illness where direct person to person transmission negates the need for temperature stability ^96,97^. Likewise, several pINV isolates retained some maintenance loci, underlining the ongoing dynamic nature of pINV evolution.

Despite the conservation of maintenance systems in PG1, we showed pINV instability in the laboratory supported by global data, highlighting that additional lineage-specific factors must contribute to plasmid instability. Beyond gene presence and absence however, sequence polymorphisms may alter function and regulation. In fact, SNP variation in key plasmid maintenance genes such as the VapB antitoxin of pINV have a stabilising effect on *S. sonnei* pINV ^98^. Although we found no PG1 associated SNPs in known toxin-antitoxin systems or other known maintenance loci, we identified PG1 associated SNPs in mob9, a component of pINV mobilisation machinery ^88^. Structural modelling predicted only a modest effect on protein stability (ΔΔG = −0.69 kcal/mol), whereas RNA secondary structure modelling suggested increased transcript stability and accessibility of the translation initiation region. This is consistent with a hypothesis that consequent relative overexpression of *mob9*, which would compromise pINV inheritance, though confirmatory work is required to support this mechanism.

The results of this work demonstrate that disease outcome in *S. flexneri* is shaped by pathogen factors at multiple levels. We found PG-level differences which could be interpreted through the lens of genetic studies on the accessory genome highlighting the differential presence of pINV. Through confirmatory experimental analyses and *in silico* work we further showed how a non-coding SNP in *mob9* represents a plausible mechanism for pINV instability in PG1 with implications for both the epidemiology and ecology of the pathogen. As well as having implications for the clinical management and surveillance of shigellosis, this work reveals that bGWAS on relatively small, but exceptionally well curated datasets from clinical studies can reveal new plausible mechanisms of pathogenesis.

## Supplementary Material

**Supplementary Table 1.** *Shigella flexneri* isolates and associated metadata used in this study.

**Supplementary Table 2.** *Shigella flexneri* publicly available dataset, associated metadata and VP mapping coverage.

**Supplementary Table 3.** List of SNPs significantly associated with case isolates output from Pyseer with annotations from SNPEff

**Supplementary Table 4.** List of unitigs significantly associated with case isolates output from Pyseer with annotations

**Supplementary Table 5.** List of COGs significantly associated with case isolates output from Pyseer with annotations

**Supplementary Figure 1.**
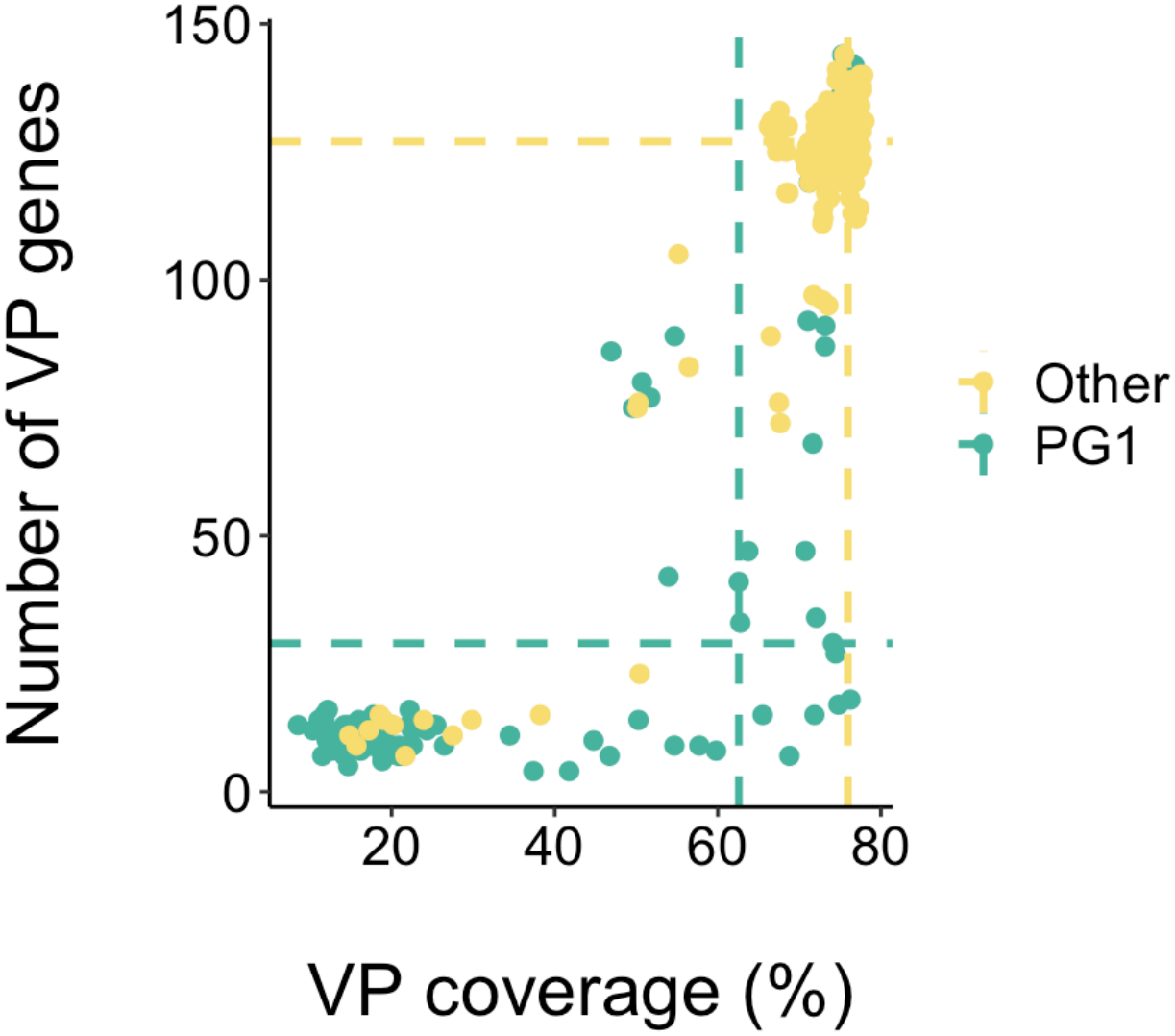
Distribution of pINV gene content and pINV coverage among *S. flexneri* isolates. Each point represents a single isolate, plotted according to the percentage mapping coverage and the number of detected genes. Isolates belonging to Phylogroup 1 are shown in green, while all other phylogroups are shown in yellow. Dashed lines indicate the median pINV coverage and gene count for each group.

**Supplementary Figure 2.**
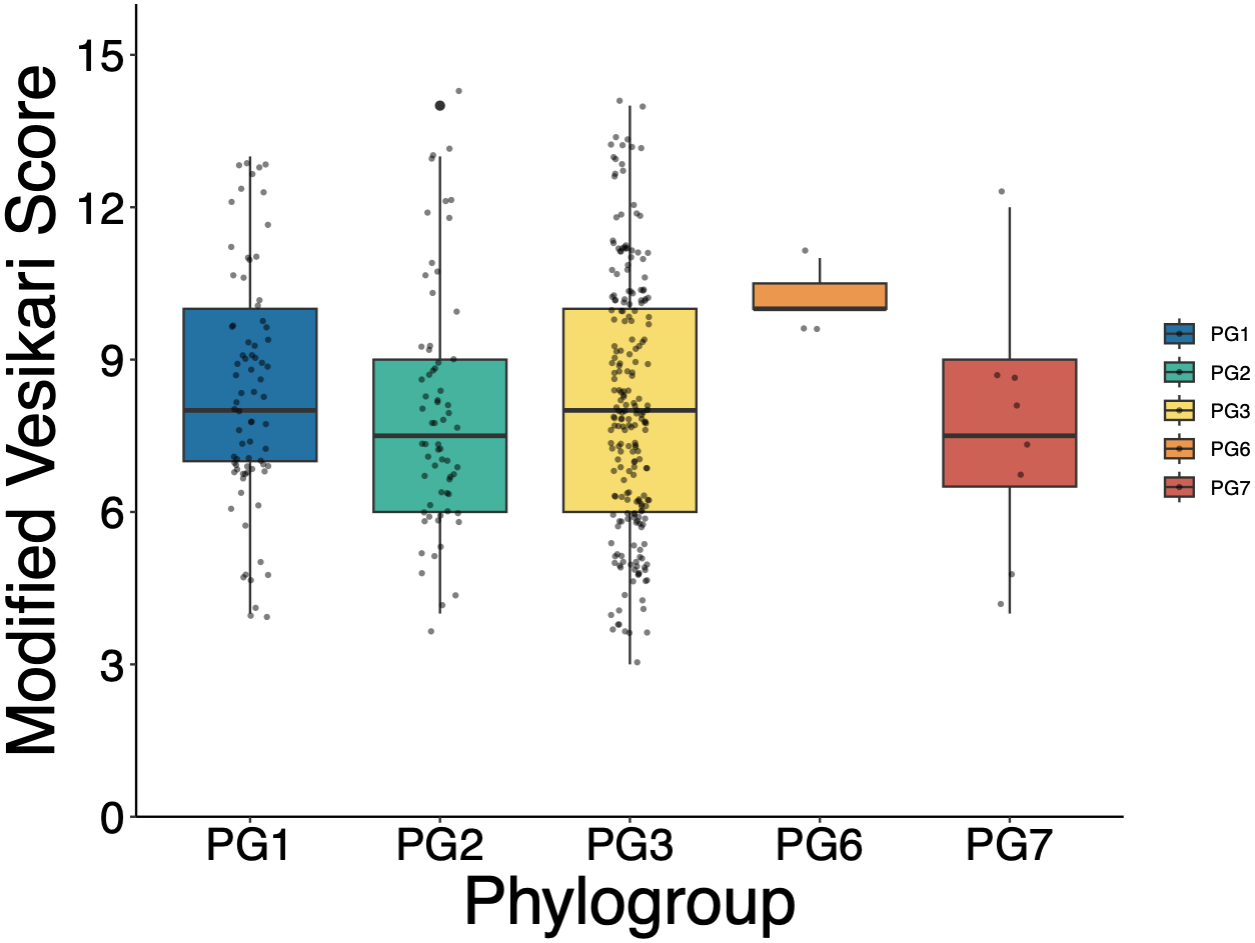
Modified-Vesikari severity scores of GEMS *S. flexneri* by phylogroup. Boxplots represent the distribution of modified-Vesikari scores for isolates grouped by phylogroup (PG1, PG2, PG3, PG6 and PG7). Individual isolates scores are shown as black dots. The plot shows the median (line), interquartile ranges (box), and range (whiskers) of the severity score for each phylogroup.

**Supplementary Figure 3.**
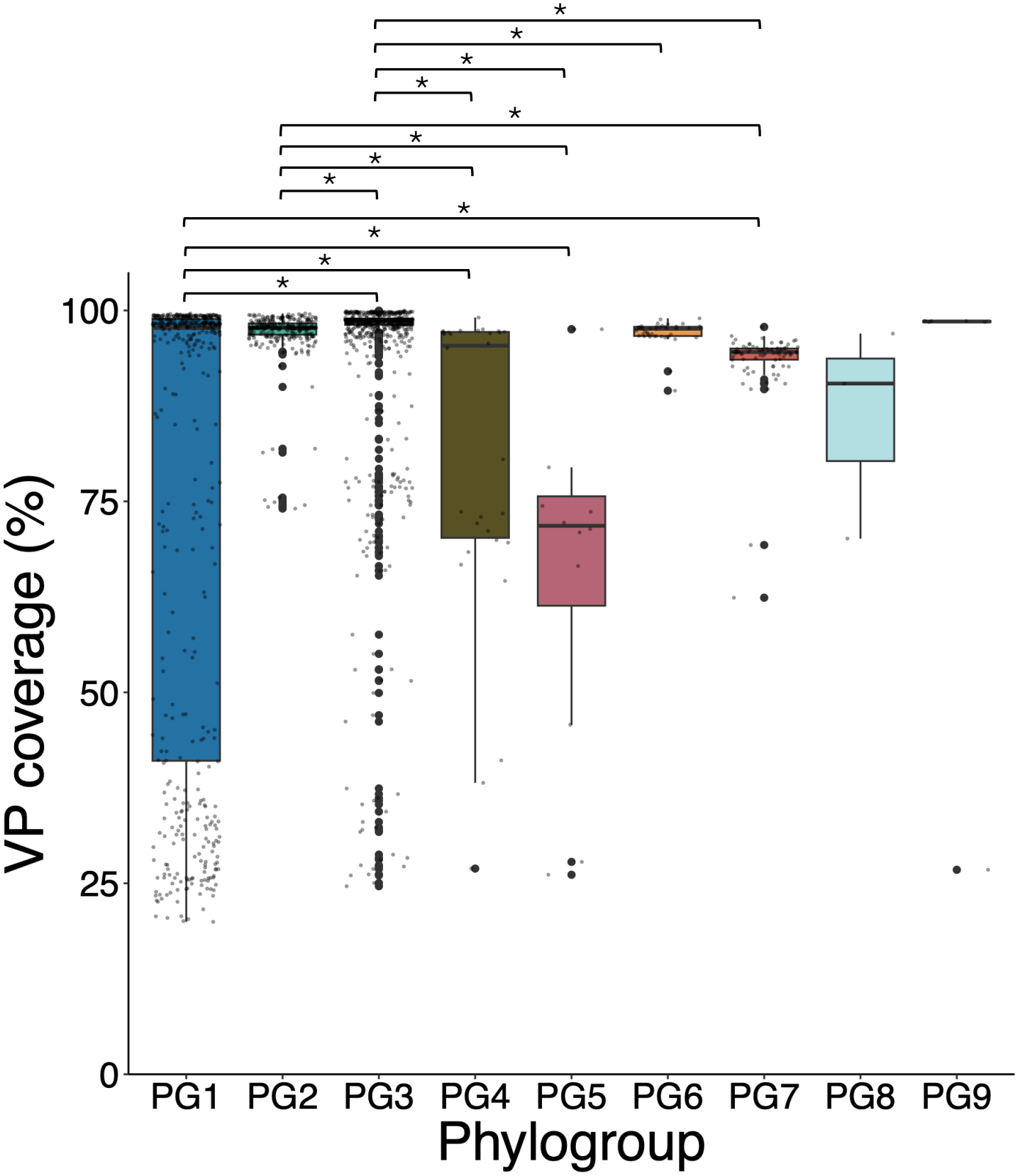
Virulence plasmid coverage across *S. flexneri* phylogroups. Boxplots represent the distribution of virulence plasmid sequence coverage (%) among a publicly available *S. flexneri* isolates assigned to phylogroups PG1-PG9. The plot shows the median (line), interquartile ranges (box), and range (whiskers) of virulence plasmid coverage. Overall differences in VP coverage between phylogroups were assessed using a Kruksal-Wallis rank-sum test, followed by post-hoc pairwise comparisons using Dunn’s test with Bonferroni correction for multiple testing. Brackets and asterisks indicate significant pairwise comparisons (*p* < 0.05).

## Author contributions

C.E.C contributed to conceptualisation, methodology, formal analysis, data curation, investigation, writing of the original draft, reviewing and editing, and visualisation. K.S.B contributed to conceptualisation, methodology, writing of the original draft, reviewing and editing, supervision, project administration and funding acquisition. R.J.B contributed to conceptualisation, data curation, formal analysis and reviewing and editing. X.X contributed to formal analysis, reviewing and editing. J.H contributed to formal analysis, resources, data curation, writing of the original draft, reviewing and editing. D.J.I contributed to data curation, resources, revieing and editing. K.L.K and S.M.T contributed to reviewing and editing, resources and data curation. P.M.D.S contributed to investigation, writing of the original draft, reviewing and editing.

## Acknowledgements

We thank members of the Baker Group and the Pathogen Dynamics Unit, for their support and discussions, and Emily Kepmin for technical assistance with laboratory experiments. We acknowledge the high-performance computing facilities at the Centre for Genomic Research (CGR), University of Liverpool and the University of Cambridge. This work was supported by Monash eResearch capabilities, including the high-performance computer M3 and Research Data Storage.

## Data availability

Short-read DNA was downloaded from the European Nucleotide Archive (ENA) by Bengtsson et al. (2022). ENA run accessions can be found in Supplementary Table 1 and can be under the project accession number PRJEB45383.

